# Thirty-year cardiovascular risk after gestational diabetes across cardiovascular-kidney-metabolic stages: a cross-sectional NHANES analysis

**DOI:** 10.64898/2026.12.14.26370423

**Authors:** Zixuan Guo, Mengxu Dai, Min Yang, Jiyu Zhu, Limei Hao, Qiao Lu

**Affiliations:** Hubei University of Medicine, Shiyan, Hubei, China; Hubei Minzu University, Enshi, Hubei, China; Jingchu University of Technology, Jingmen, Hubei, China; Hubei University of Science and Technology, Xianning, Hubei, China

**Keywords:** gestational diabetes, cardiovascular-kidney-metabolic syndrome, PREVENT, long-term risk, NHANES, women’s health

## Abstract

**Aims:** We quantified model-estimated 30-year cardiovascular disease (CVD) risk after gestational diabetes (GDM) and described its distribution across cardiovascular-kidney-metabolic (CKM) stages.

**Methods:** We staged 10,444 women aged 30–79 years in NHANES 2007–2018. Among 4,521 women aged 30–59 years with both PREVENT estimates, survey-weighted models compared 30-year risk by GDM history, adjusting for age, race/ethnicity, education, income, and smoking. The overall comparison was primary; stage-specific and current-diabetes analyses were exploratory.

**Results:** 30-year risk was 18.6% with GDM versus 14.3% without (difference 4.26 percentage points, 95% CI 2.90–5.62). The difference was detected in stage 2 (23.3% vs 18.7%; 4.61 points, 2.91–6.31) but not stages 0–1 (8.05% vs 7.99%; 0.07 points, −0.37 to 0.50). Adding current diabetes, a PREVENT input, made the stage 2 difference null-compatible (−0.24 points, −1.35 to 0.87).

**Conclusions:** GDM history was associated with higher model-estimated 30-year CVD risk, expressed in CKM stage 2 in exploratory analyses. These estimates describe risk-factor burden; they do not represent observed events, independent GDM effects, or validated treatment thresholds.

## Introduction

Women with gestational diabetes mellitus (GDM) have increased cardiovascular disease (CVD) risk later in life.^1–6^ GDM affects approximately 7.6% of US women and is associated with a nearly 10-fold risk of type 2 diabetes.^7–9^ It has also been associated with long-term cardiac mortality.^10^ Although diabetes progression explains part of the cardiovascular association, women without subsequent diabetes may still carry hypertension, dyslipidemia, and kidney disease.^1,3,6^ Progression to diabetes also determines later microvascular and cardiovascular complications.^11^ Pregnancy therefore provides an early opportunity to identify women for long-term risk-factor assessment.

The cardiovascular-kidney-metabolic (CKM) framework integrates adiposity, metabolic risk factors, chronic kidney disease (CKD), and clinical CVD into a single prevention-oriented system.^12,13^ Stage 2 is defined by diabetes, hypertension, hypertriglyceridemia or metabolic syndrome, or moderate-to-high-risk CKD. Stage 3 adds subclinical CVD or risk equivalents, including very-high-risk CKD and a 10-year PREVENT risk of at least 20%. Stage 4 denotes clinical CVD. The framework has been used to describe the distribution of CKM stages in US adults, and higher stages have been associated with all-cause and cardiovascular mortality.^14,15^ A recent NHANES analysis found a higher CKM stage after GDM among younger women, and a claims-based analysis reported more postpartum cardiometabolic diagnoses; neither quantified long-term absolute risk.^16,17^ The framework is intended to move prevention from single risk factors to the combined cardiometabolic phenotype, but it leaves open whether the excess long-term cardiovascular risk after GDM is concentrated at a particular stage.

The PREVENT equations estimate 10- and 30-year CVD risk from routine risk factors and are recommended for adults aged 30–59 years.^13,18^ The 30-year estimate does not define CKM stage, so a woman can remain in stage 2 despite high estimated long-term risk. However, stage 2 includes diabetes, itself a PREVENT input. Any concentration in stage 2 could therefore reflect current diabetes distribution rather than an independent stage effect.

We examined 30-year CVD risk across CKM stages in a nationally representative sample of US women with and without GDM. We had three aims: first, to quantify the adjusted difference in 30-year risk overall; second, to describe its distribution across CKM stages 0–1 and stage 2; and third, to examine the structural effect of adding current diabetes, itself a PREVENT input, to the stage-specific model. The overall comparison was primary; stage-specific and current-diabetes models were exploratory. Advanced CKM and its defining components were secondary descriptive analyses.

## Subjects, Materials and Methods

### Data source and study population

NHANES uses a stratified, multistage probability design to represent the non-institutionalized US population, combining household interviews with standardized examinations and laboratory testing.^19^ Linked mortality data were used only in exploratory analyses.^20^ We combined the 2007– 2008 through 2017–2018 cycles because the reproductive-health question required to define GDM was not consistently available in earlier cycles.

The sequential cohort included 59,842 NHANES participants and 13,724 women aged 30–79 years. A valid pregnancy history and GDM response were available for 10,681 women. After excluding 126 currently pregnant women and 80 with unknown pregnancy status, 10,475 remained. Thirty were not eligible for mortality linkage and one had no core CKM measurement, leaving 10,444 women with a positive examination weight and at least one core CKM measurement.

Mortality-linkage eligibility was used to maintain one source cohort for the cross-sectional and exploratory mortality analyses, not as a biological eligibility criterion. We therefore repeated the PREVENT analyses after restoring these 30 participants. Women reporting borderline GDM (n=99) were retained in the survey standard population but excluded from the two-group comparisons. The comparison group was parous women without GDM.

### GDM history and current diabetes

GDM history was based on the reproductive-health question asking whether a clinician had ever told the participant that she had diabetes during pregnancy. Current diabetes was defined by a self-reported clinician diagnosis, fasting plasma glucose of at least 126 mg/dL, or hemoglobin A1c of at least 6.5%. Prediabetes was defined by fasting plasma glucose of 100–125 mg/dL or hemoglobin A1c of 5.7–6.4% without meeting the diabetes definition. For explanatory analyses, participants were cross-classified by GDM history and current diabetes.

### CKM staging

Stages were assigned using the American Heart Association framework.^12^ Stage 0 indicated no measured CKM risk factor. Stage 1 included excess or dysfunctional adiposity or prediabetes. Stage 2 included diabetes, hypertension, hypertriglyceridemia or metabolic syndrome, or moderate-to-high-risk CKD. Stage 3 was operationalized as a 10-year PREVENT risk of at least 20% or very-high-risk CKD. The 2026 guideline defines stage 3 as subclinical CVD with CKM risk factors or a risk equivalent, where the risk equivalents are very-high-risk CKD and a 10-year PREVENT-CVD risk of at least 20%.^13^ Because an unmeasured subclinical abnormality can only move a woman to a lower stage, stage 3 prevalence is a lower bound. Stage 4 included self-reported heart failure, coronary heart disease, angina, myocardial infarction, or stroke. Cardiovascular history variables were mapped separately.

Estimated glomerular filtration rate was calculated using the race-free 2021 CKD-EPI creatinine equation, with sex-specific parameters (for women, κ=0.7 and α=−0.241).^21^ Very-high-risk kidney disease was defined using eGFR and urine albumin-to-creatinine ratio (UACR): eGFR below 30 mL/min/1.73 m², eGFR below 45 with UACR of at least 30 mg/g, or eGFR below 60 with UACR of at least 300 mg/g. Moderate-to-high-risk kidney disease was defined as eGFR below 60 or UACR of at least 30 mg/g. Overweight or obesity used body mass index and waist thresholds.

Asian-specific thresholds were applied only in 2011–2018, when RIDRETH3 permitted identification of Asian participants; the 2007–2010 cycles used non-Asian thresholds because those cycles did not provide RIDRETH3. A harmonized-threshold audit showed that this affected only the distinction between stages 0 and 1, not advanced CKM. Hypertension was defined as systolic blood pressure of at least 130 mmHg, diastolic blood pressure of at least 80 mmHg, or antihypertensive medication use.

Stage assignment used observed information only: when a criterion required a measurement that was missing, that criterion was scored as not met and staging continued with the remaining information. Because an unmeasured abnormality can only move a woman towards a lower stage, the resulting prevalence of advanced CKM is a lower bound. We report the availability of each staging determinant by GDM group and repeated the principal models after requiring complete determinants for the relevant stage.

### PREVENT risk estimation

Ten- and 30-year total CVD risks were estimated using the PREVENT base model through the preventr package (version 0.12.2).^18^ Inputs were age, sex, systolic blood pressure, antihypertensive treatment, total and HDL cholesterol, statin treatment, diabetes, smoking, eGFR, and body mass index. Inputs were restricted to the clinically permitted ranges used by the package. NHANES does not provide a single medication variable identical to the PREVENT statin input, so any reported cholesterol-lowering medication was used as the primary proxy; extreme-scenario sensitivity analyses assigned all participants to no statin or all to statin treatment. The PREVENT full model, additionally incorporating hemoglobin A1c and UACR, was used as a further sensitivity analysis. Thirty-year risk was calculated only for ages 30–59 years, as required by the equations.

PREVENT estimates are model-based risks derived from current measurements; they are not observed incident events in this study. GDM is not a predictor in PREVENT, so between-GDM comparisons describe differences in the current risk-factor profile and do not estimate an independent GDM coefficient.

### Outcomes and statistical analysis

The analysis was not preregistered. The overall 30-year comparison is primary; stage-specific comparisons, the 30% threshold, component analyses, and current-diabetes models were exploratory and are reported as hypothesis-generating.

The primary outcome was model-based 30-year CVD risk. Secondary outcomes were advanced CKM (stage 3 or 4), its three mutually exclusive defining components, and the proportion of women below the 10-year 20% threshold but at or above a descriptive 30-year 30% anchor. The 30% anchor is a descriptive high-risk threshold, not a validated decision limit.

All analyses accounted for strata and primary sampling units, with lonely primary sampling units adjusted. Six-cycle mobile examination center (MEC) weights were calculated as WTMEC2YR/6. For advanced CKM, MEC weights with stabilized availability weights were primary because stages 3–4 are defined by clinical CVD, very-high-risk CKD, or 10-year PREVENT risk rather than by triglycerides. Fasting-weighted analyses (WTSAF2YR/6), which characterize the fasting-dependent components used in earlier CKM stages, were retained as sensitivity analyses with a different target population. For PREVENT outcomes, MEC weights with availability weighting were used and fasting-weighted analyses were repeated for robustness.

PREVENT inputs were available for 7,511 of 10,444 participants in the full cohort and 4,574 of 6,491 participants aged 30–59 years. For the MEC-weighted PREVENT analyses, stabilized inverse-probability-of-availability weights were generated. The numerator model included GDM category, age, race and ethnicity, and survey cycle; the denominator additionally included education, income-to-poverty ratio, body mass index, current diabetes, hypertension, and clinical CVD. Weights were trimmed at the 1st and 99th percentiles and multiplied by the MEC weight. The resulting stabilized weights ranged from 0.83 to 1.23 in the full cohort and from 0.80 to 1.23 in the younger cohort; effective sample sizes were 3,860 and 2,462, respectively. Balance diagnostics are reported in the Supplementary Material. The estimand is a cycle-conditional weighted average for women who contributed PREVENT inputs, not an estimate for all eligible women.

Advanced CKM prevalence was compared using survey-weighted logistic regression. Direct age standardization used the full eligible cohort’s 10-year age bands and the complete covariance matrix of the age- and group-specific estimates. Regression models were unadjusted, adjusted for age and race and ethnicity, and additionally adjusted for education, income-to-poverty ratio, and smoking. For women aged 30–59 years, survey-weighted linear regression estimated adjusted between-group differences in 30-year PREVENT percentage points. Models were fitted in the overall younger cohort, CKM stages 0–1, stage 2, and current-diabetes strata. A GDM-by-stage interaction term (stages 0–1 vs 2) was added to the stages 0–2 model.

Two adjustment levels are distinguished. *Fully covariate-adjusted* denotes models containing age, race and ethnicity, education, income-to-poverty ratio, and smoking. *PREVENT full risk specification* denotes the PREVENT equation that additionally uses hemoglobin A1c and UACR; this is a different risk model, not a more complete covariate adjustment.

Current diabetes is itself an input to PREVENT, creating structural coupling between the covariate and the model-based outcome. As a structural sensitivity analysis, we added current diabetes to the stage 2 model while retaining the same covariate set and the same 2,231 women. We also fitted separate models within current-diabetes strata. These analyses describe how the model output changes when one of its inputs is conditioned on; they do not test causal mediation, independence, or absence of a residual association.

### Sensitivity analyses

Advanced-CKM models and 30-year comparisons were re-estimated after restricting to women with complete determinants for the relevant stage: eGFR, UACR, triglycerides, waist circumference, blood pressure and antihypertensive treatment, glycemic status, and the five cardiovascular conditions for advanced CKM, and the same set without cardiovascular history for stages 0–2. Covariates with missing values were modeled using explicit missing-indicator terms.

Because PREVENT truncates body mass index at 39.9 kg/m², models were repeated after restricting to a measured body mass index of 18.5–39.9 kg/m². The 99 women reporting borderline GDM were reassigned to the GDM group. Live births were added as a continuous term, and the base and parity-adjusted models were fitted in the same women. The 30-year difference was re-estimated after excluding women with clinical CVD, because PREVENT is intended for primary prevention. The very-high-risk kidney component was re-estimated with Firth penalization and with a replicate-weight bootstrap because it contained few exposed cases. Leave-one-cycle-out analyses examined dependence on survey cycle. Age was also entered as 10-year bands and as natural splines with 3 and 4 degrees of freedom. The overall and stage-specific 30-year models were repeated after including participants who had been excluded solely for mortality-linkage ineligibility, with PREVENT risks and availability weights rebuilt in the expanded cohort. These analyses assess robustness.

Analyses used R 4.4.2 with survey 4.5, survival, and preventr 0.12.2. Two-sided 95% confidence intervals are reported. Primary P values are unadjusted. For every regression, the reported N was extracted from the fitted model after all outcome- and covariate-specific missingness had been applied. AI-assisted tools were used for language editing, not for data generation, image creation, or analytic decision-making; all reported estimates were checked against saved outputs.

### Ethics

NHANES participants provided informed consent, and the survey protocol was approved by the National Center for Health Statistics Research Ethics Review Board. This secondary analysis used de-identified public-use data.

## Results

### Cohort characteristics

Among 10,444 eligible women (Figure 1), 868 reported GDM and 9,477 reported no GDM; 99 reported borderline GDM. Women with GDM were 5.9 years younger and had higher body mass index (31.8 vs 29.7 kg/m²), waist circumference (102.4 vs 98.4 cm), and hemoglobin A1c (6.09% vs 5.68%). Current diabetes was more than twice as prevalent (32.8% vs 12.8%), and the GDM group also had higher triglycerides and more dyslipidemia in fasting-weighted estimates (Table 1). All women without GDM who answered the pregnancy-history item reported a previous pregnancy, and nearly all reported at least one live birth (9,020/9,059 without GDM and 863/864 with GDM).

**Figure 1.**
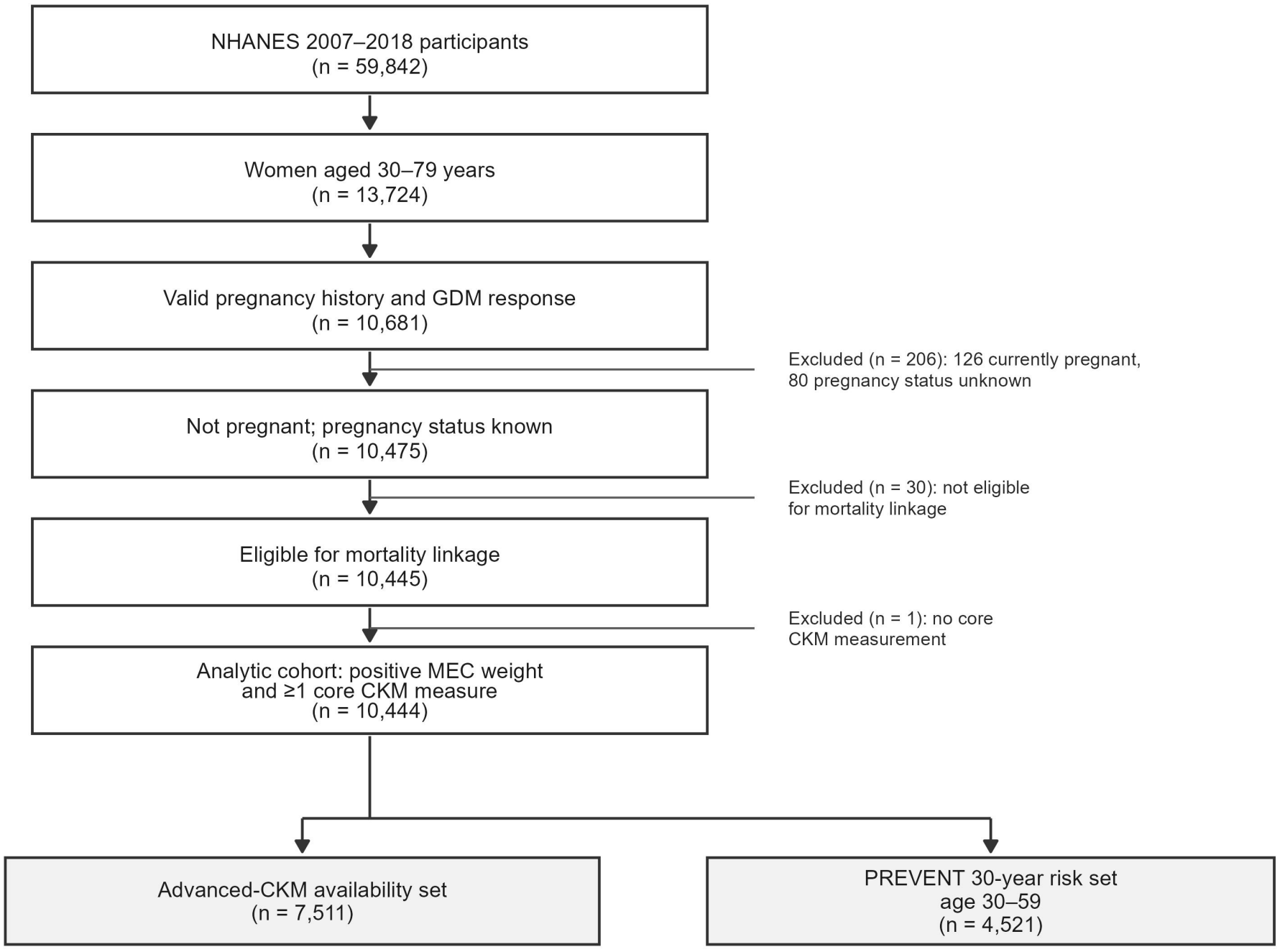
Cohort construction. Eligibility steps, exclusions, and unweighted sample sizes are shown sequentially. All 30 participants excluded by the mortality-linkage restriction were restored in a sensitivity analysis. PREVENT outputs are estimated risks, not observed events.

**Table 1.** Weighted characteristics by GDM history. Continuous variables are weighted means (SE); categorical variables are weighted percentages (SE). MEC weights are used except for triglycerides and dyslipidemia (fasting weights). Available n is the number with non-missing data (no GDM / GDM).

| **Characteristic** | **Available n (no GDM / GDM)** | **No GDM (n=9,477)** | **GDM history (n=868)** |
|---|---|---|---|
| Age, years | 9,477 / 868 | 53.33 (0.18) | 47.45 (0.45) |
| Body mass index, kg/m² | 9,388 / 863 | 29.67 (0.13) | 31.76 (0.36) |
| Waist circumference, cm | 9,139 / 849 | 98.35 (0.28) | 102.43 (0.74) |
| Systolic blood pressure, mmHg | 9,108 / 838 | 122.26 (0.29) | 118.89 (0.80) |
| Total cholesterol, mg/dL | 9,043 / 844 | 201.87 (0.65) | 196.24 (2.06) |
| HDL cholesterol, mg/dL | 9,043 / 844 | 59.21 (0.32) | 53.39 (0.78) |
| Triglycerides, mg/dL | 4,362 / 400 | 115.8 (1.37) | 147.1 (13.0) |
| Hemoglobin A1c, % | 9,162 / 852 | 5.68 (0.01) | 6.09 (0.05) |
| eGFR, mL/min/1.73 m² | 9,010 / 836 | 91.92 (0.33) | 97.86 (0.67) |
| UACR, mg/g | 9,365 / 862 | 30.17 (2.20) | 48.63 (9.39) |
| Income-to-poverty ratio | 8,588 / 797 | 3.04 (0.04) | 2.96 (0.08) |
| Overweight/obesity | 9,359 / 862 | 77.03 (0.66) | 84.84 (1.57) |
| Prediabetes | 9,477 / 868 | 38.45 (0.70) | 42.75 (2.28) |
| Current diabetes | 9,474 / 868 | 12.79 (0.51) | 32.80 (2.33) |
| Hypertension | 9,074 / 821 | 50.36 (0.74) | 45.58 (2.71) |
| Dyslipidemia | 8,422 / 813 | 51.70 (1.30) | 65.30 (2.81) |
| Moderate-to-high-risk CKD | 9,477 / 868 | 14.73 (0.51) | 14.52 (1.83) |
| Clinical cardiovascular disease | 9,477 / 868 | 8.33 (0.40) | 9.95 (1.51) |
| Non-Hispanic White | 9,477 / 868 | 67.95 (1.53) | 61.88 (2.63) |
| Non-Hispanic Black | 9,477 / 868 | 12.17 (0.85) | 10.90 (1.14) |
| Mexican American | 9,477 / 868 | 7.36 (0.71) | 11.49 (1.50) |
| Other Hispanic | 9,477 / 868 | 5.69 (0.54) | 6.27 (0.79) |
| Other race/ethnicity | 9,477 / 868 | 6.83 (0.45) | 9.46 (1.42) |
| Current smoking | 9,477 / 868 | 18.02 (0.71) | 17.91 (1.91) |
| Gravidity, median (IQR) | 9,475 / 868 | 3 (2–4) | 3 (2–5) |
| At least one live birth, n/N | 9,059 / 864 | 9,020 / 9,059 | 863 / 864 |

Live-birth row is unweighted. All women who answered the pregnancy item reported a previous pregnancy; 39 women without GDM and 1 with GDM reported no live birth.

### Thirty-year cardiovascular risk overall and by CKM stage

Among 4,521 women aged 30–59 years with both PREVENT estimates, mean 10-year risk was 3.57% in women with GDM and 2.74% in women without GDM. After full covariate adjustment, adjusted mean estimated 30-year risk was 18.6% with GDM and 14.3% without, a difference of 4.26 percentage points (95% CI 2.90–5.62; model n=4,155). Age- and race-adjusted and PREVENT full-specification estimates were similar (Supplementary Table S4). Restoring the 30 participants excluded solely for mortality-linkage ineligibility added 8 to the 30-year analysis set (n=4,529). The estimates were essentially unchanged: overall difference 4.26 points (2.91–5.62), stages 0–1 difference 0.09 points (−0.34 to 0.52), and stage 2 difference 4.61 points (2.91–6.31) (Supplementary Table S9).

The composite of CKM stages 0–2 was not homogeneous. In stages 0–1, adjusted mean 30-year risk was 8.05% with GDM and 7.99% without GDM (difference 0.07 points, −0.37 to 0.50; n=1,648). In stage 2, adjusted mean 30-year risk was 23.3% with GDM and 18.7% without GDM (difference 4.61 points, 2.91–6.31; n=2,231). The GDM-by-stage interaction for adjusted mean 30-year risk within stages 0–2 was 3.64 points (1.93–5.34; P=0.0001). In exploratory analyses, the excess after GDM was therefore concentrated in stage 2 rather than spread uniformly across stages 0–2.

The distribution of risk showed the same pattern. Overall, 19.4% of women with GDM and 9.4% without GDM had a 30-year risk of at least 30%. In stage 2, the corresponding proportions were 24.1% and 14.9%. In stages 0–1, 0.00% of women with GDM and 0.03% without GDM crossed the 30% anchor (one woman without GDM). Table 2 and Figure 2 present the adjusted estimates.

**Figure 2.**
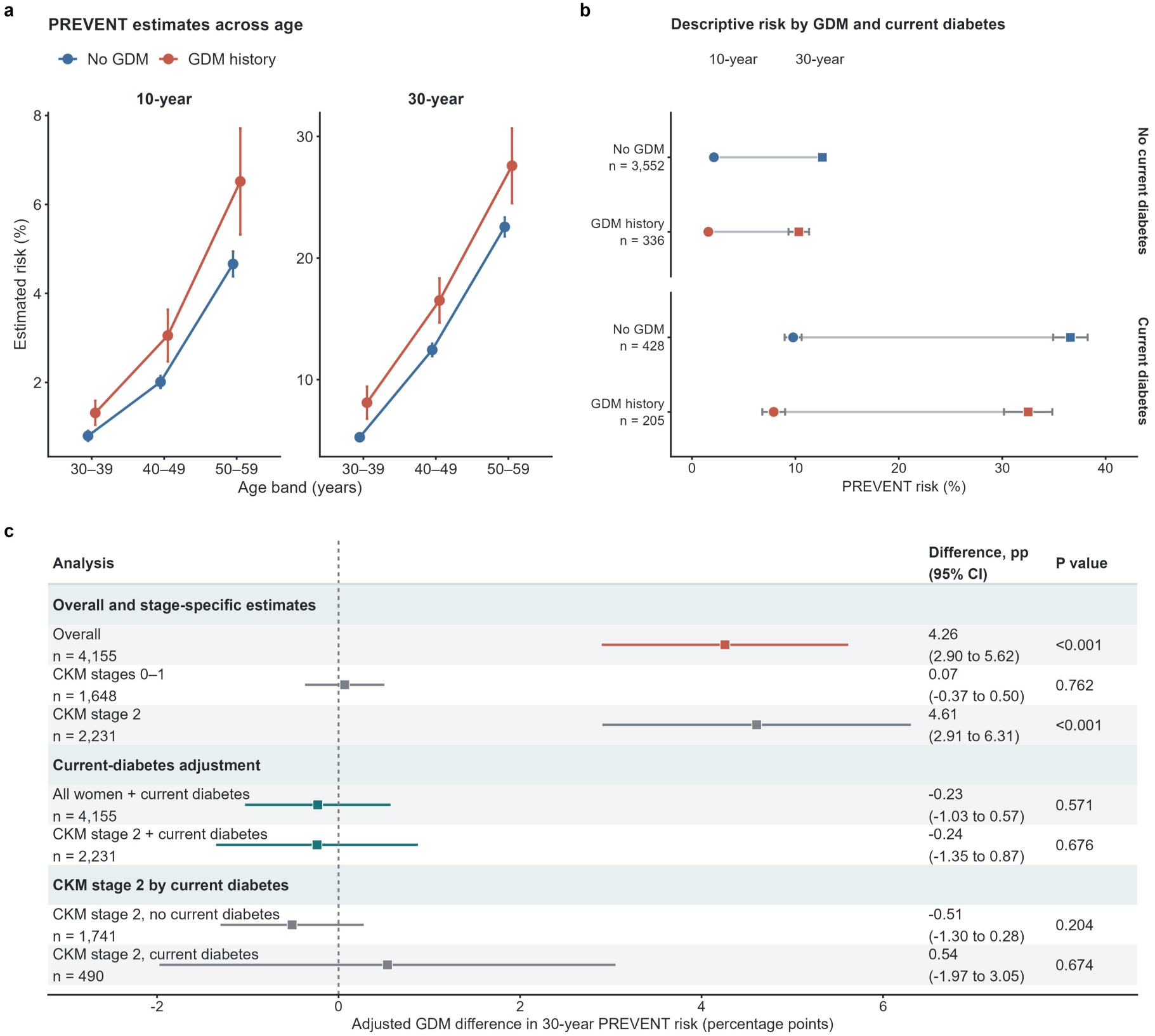
PREVENT estimates across age and structural sensitivity to current diabetes. Panel a shows MEC + availability-IPW mean 10- and 30-year estimates by age band and GDM history; bands are separate cross-sectional groups. Panel b shows descriptive estimates among women aged 30–59 years with both estimates, by GDM history and current diabetes. Panel c shows exploratory adjusted GDM differences in 30-year risk overall, in CKM stages 0–1 and stage 2, after adding current diabetes, and within stage 2 strata; model n is per row. Models adjusted for age, race and ethnicity, education, income-to-poverty ratio, and smoking. Current diabetes is a PREVENT input; these are structural descriptions, not mediation. Error bars are 95% CIs.

**Table 2.** Advanced CKM and 30-year cardiovascular risk.

| **Panel A. Advanced CKM** |  |  |  |  |
| **Analysis** | **N** | **No GDM** | **GDM history** | **Effect estimate** |
|---|---|---|---|---|
| MEC + availability-IPW age-standardized prevalence, % (primary) | 7,511 | 11.96 (SE 0.49) | 17.23 (SE 2.73) | Difference 5.27 pp (−0.22 to 10.76) |
| Fasting-weighted age-standardized prevalence, % (sensitivity) | 3,431 | 12.74 (SE 0.69) | 24.12 (SE 3.75) | Difference 11.37 pp (4.14–18.61) |
| Fully covariate-adjusted OR, MEC + availability IPW (primary) | 6,770 | — | — | 2.11 (1.34–3.32) |
| Fully covariate-adjusted OR, fasting weight (sensitivity) | 3,077 | — | — | 2.11 (1.11–4.02) |
| Complete CKM determinants, MEC + availability IPW (sensitivity) | 6,680 | — | — | 2.04 (1.29–3.24) |
| Body mass index 18.5–39.9 kg/m<sup>2</sup>, MEC + availability IPW (sensitivity) | 5,971 | — | — | 1.84 (1.12–3.03) |
| **Panel B. Adjusted 30-year risk, ages 30–59** |  |  |  |  |
| **Group** | **Model N** | **No GDM, % (SE)** | **GDM, % (SE)** | **Difference, pp (95% CI)** |
| All women | 4,155 | 14.3 (0.2) | 18.6 (0.7) | 4.26 (2.90–5.62) |
| CKM stages 0–1 | 1,648 | 7.99 (0.1) | 8.05 (0.2) | 0.07 (−0.37 to 0.50) |
| CKM stage 2 | 2,231 | 18.7 (0.2) | 23.3 (0.8) | 4.61 (2.91–6.31) |
| All women, additionally adjusted for current diabetes | 4,155 | 14.8 (0.1) | 14.6 (0.4) | −0.23 (−1.03 to 0.57) |
| CKM stage 2, additionally adjusted for current diabetes | 2,231 | 19.3 (0.2) | 19.1 (0.5) | −0.24 (−1.35 to 0.87) |
| CKM stage 2, no current diabetes | 1,741 | 16.2 (0.2) | 15.7 (0.4) | −0.51 (−1.30 to 0.28) |
| CKM stage 2, current diabetes | 490 | 33.3 (0.8) | 33.8 (1.1) | 0.54 (−1.97 to 3.05) |
| **Panel C. 30-year risk ≥30%** |  |  |  |  |
| **Group** | **No GDM, % (SE)** | **GDM, % (SE)** |  |  |
| All women | 9.4 (0.6) | 19.4 (2.7) |  |  |
| CKM stages 0–1 | 0.03 (0.03) | 0.00 (0.00) |  |  |
| CKM stage 2 | 14.9 (1.0) | 24.1 (3.6) |  |  |

Panel A gives the primary MEC + availability-IPW analysis and the fasting-weighted sensitivity analysis, which represents a different target population. Panel B gives primary 30-year estimates and exploratory current-diabetes models; Panel C gives descriptive proportions. Full adjustment: age, race and ethnicity, education, income-to-poverty ratio, smoking. Current diabetes is a PREVENT input; current-diabetes rows are structural, not mediation. Differences use unrounded estimates.

### Advanced CKM

In the primary MEC + availability-IPW analysis, the unadjusted odds ratio for advanced CKM was 0.87 (95% CI 0.61–1.23). Adjustment for age and race and ethnicity reversed the direction (OR 1.92, 1.26–2.92), and full covariate adjustment gave an OR of 2.11 (1.34–3.32; n=6,770). The fasting-weighted sensitivity analysis gave the same fully adjusted point estimate with a wider interval (OR 2.11, 1.11–4.02; n=3,077).

The primary age-standardized advanced-CKM prevalence was 17.2% with GDM versus 12.0% without GDM (difference 5.27 percentage points, −0.22 to 10.76; p=0.060). The corresponding fasting-weighted prevalence was 24.1% versus 12.7% (difference 11.37 points, 4.14–18.61). The fully adjusted OR was 2.11 under both schemes, but the absolute differences and their intervals varied with the target population and weighting scheme. Neither absolute-risk estimate was selected on the basis of statistical significance.

With complete advanced-CKM determinants, the adjusted OR was 2.04 (1.29–3.24; n=6,680) with availability weights and 2.00 (1.03–3.90; n=3,035) with fasting weights. Restriction to measured body mass index 18.5–39.9 kg/m² gave an OR of 1.84 (1.12–3.03; n=5,971). Neither analysis reversed the odds contrast (Table 2).

### Advanced CKM composition

Advanced CKM was descriptively decomposed into three mutually exclusive components in the order in which the framework applies them: clinical CVD (stage 4), very-high-risk CKD without clinical CVD, and a 10-year PREVENT risk of at least 20% without either of the other two. In the MEC + availability-IPW prevalence set (n=7,445), most observed advanced-CKM cases among women with GDM were in the clinical-CVD component (Figure 3).

**Figure 3.**
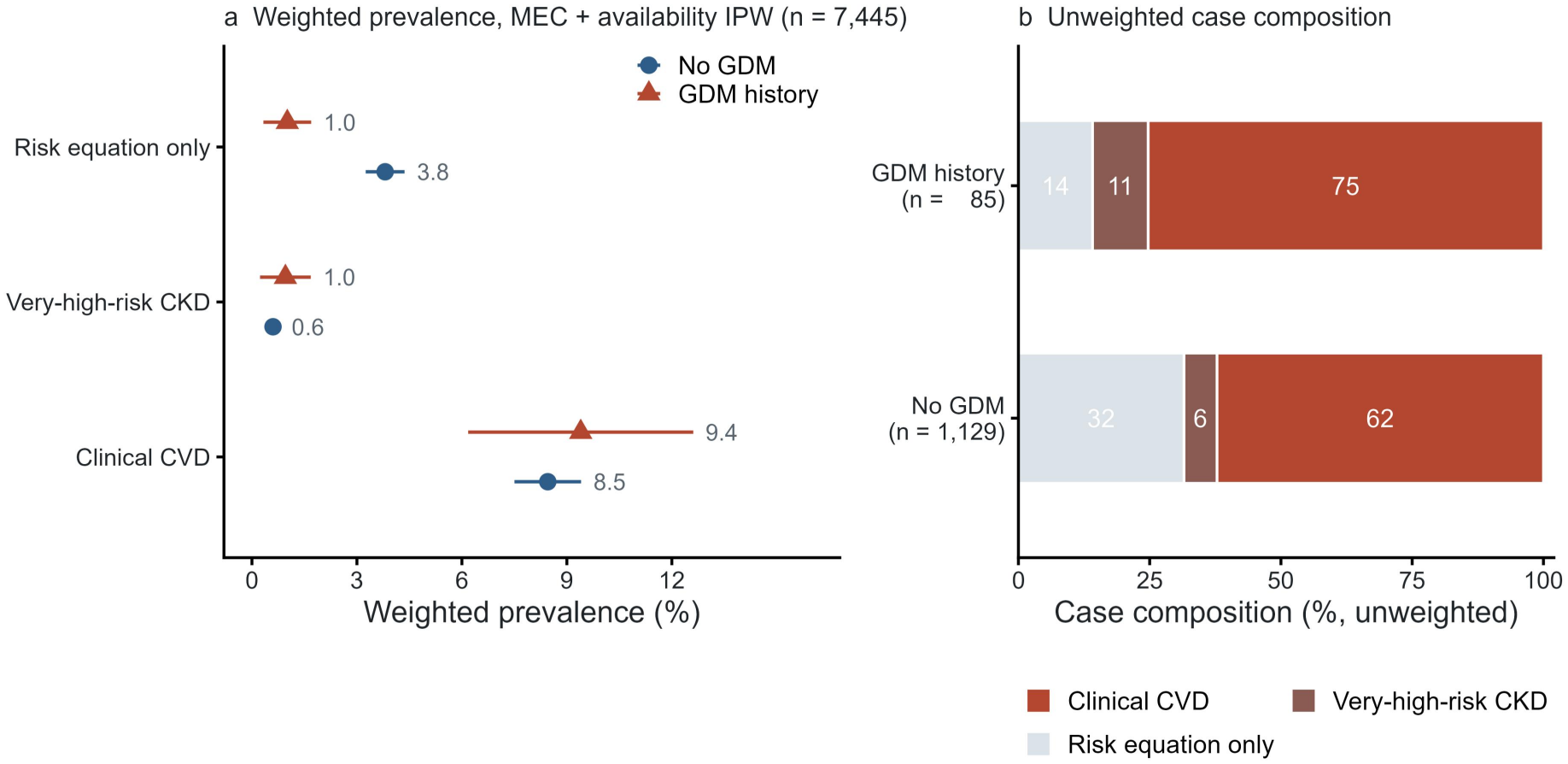
Descriptive composition of advanced CKM. Panel a shows survey-weighted prevalence of the three mutually exclusive components defining advanced CKM, by GDM history, in the MEC + availability-IPW set (n=7,445); error bars are 95% CIs. Panel b shows unweighted distribution of observed advanced-CKM cases across components. The risk-equation component uses predicted rather than diagnosed disease. Counts, proportions, and odds ratios are in the Supplementary Material.

Clinical CVD was present in 9.4% of women with GDM and 8.5% of women without GDM (age- and race-adjusted OR 1.85, 1.20–2.85; fully adjusted OR 2.01, 1.27–3.17; fully adjusted component models n=6,770). Very-high-risk CKD without clinical CVD was present in 1.0% and 0.6%, but this component contained only nine women with GDM. Its age- and race-adjusted estimate was unstable (OR 2.72, 1.12–6.63; Firth 2.39, 1.19–4.80; replicate-weight interval 0.26–29.0), and full adjustment attenuated it (OR 2.09, 0.81–5.39; Firth 1.84, 0.86–3.92). It is therefore reported as hypothesis-generating rather than as an established component. The risk-equation-only component was less common after GDM: 1.0% versus 3.8% (age- and race-adjusted OR 1.06, 0.47–2.38; fully adjusted OR 1.37, 0.65–2.91). Among the 85 women with GDM and advanced CKM, 64 had clinical CVD, 9 had very-high-risk kidney disease, and 12 crossed only the risk threshold. This descriptive composition shows that the association was not restricted to the model-generated risk-equation component.

### Structural sensitivity to current diabetes

Within CKM stage 2 (n=2,231), adding current diabetes to the same covariate set moved the adjusted difference from 4.61 points (2.91–6.31) to −0.24 points (−1.35 to 0.87); adjusted means were 19.3% versus 19.1%. The difference therefore became null-compatible after conditioning on a PREVENT input. Within stage 2, the difference was −0.51 points (−1.30 to 0.28) among women without current diabetes (n=1,741) and 0.54 points (−1.97 to 3.05) among women with current diabetes (n=490); both estimates were imprecise.

The overall difference showed the same pattern: −0.23 points (−1.03 to 0.57). Among all women without current diabetes, the estimate was −0.12 points (−0.67 to 0.44); among women with current diabetes, it was −0.11 points (−2.55 to 2.34). Because current diabetes is also a PREVENT input, these are structural descriptions, not evidence of mediation or proof of no residual association; the current-diabetes strata were imprecise.

Descriptively, mean 30-year risk was 32.5% among women with GDM and current diabetes, 10.3% among women with GDM but no current diabetes, 36.6% among women with current diabetes but no GDM, and 12.6% among women with neither. These unadjusted group means identify the high-risk groups but are not estimates of an independent GDM effect (Figure 2).

### Threshold cross-classification

Among the 4,521 women aged 30–59 years with both estimates, 18.4% of women with GDM and 8.9% without GDM were below the 10-year 20% threshold but at or above the 30-year 30% anchor (unadjusted difference 9.54 points, 4.45–14.64; fully adjusted difference 11.37 points, 6.23–16.52). A 10-year risk of 20% corresponded to a 30-year risk of about 54–58%, whereas a 30-year risk of 30% corresponded to a 10-year risk of about 6%. The 30% anchor is descriptive, not a validated decision limit; the cross-classification is shown in Supplementary Table S7.

### Sensitivity analyses

The primary 30-year difference was stable across sensitivity analyses. Excluding women with clinical CVD gave a difference of 3.92 points (2.53–5.30; n=3,912); the fasting-weighted estimate in the same exclusion set was 4.76 points (2.64–6.87; n=1,749). Requiring complete early-CKM determinants in the stages 0–2 analysis gave 4.53 points (2.46–6.61; n=1,765). Restricting to a measured body mass index of 18.5–39.9 kg/m² gave 3.82 points (2.43–5.21; n=3,612).

Reassigning borderline GDM to the GDM group gave 3.65 points (2.35–4.96; n=4,204). Assigning all participants to no statin treatment gave 4.40 points (3.02–5.78); assigning all to statin treatment gave 4.30 points (2.89–5.71). Leaving out one cycle at a time produced adjusted differences from 4.15 to 4.63 points. Age-band and spline specifications left the headline contrast stable.

Parity was higher after GDM, so live births were added as a continuous term. Among the 3,954 women with complete data for both models, the adjusted 30-year difference was 4.28 points (2.92– 5.64) before and 4.37 points (2.98–5.76) after adding live births; restricting to women with one to four live births gave 4.40 points (2.95–5.86) before and 4.45 points (2.97–5.92) after. Parity adjustment therefore left the estimate essentially unchanged.

## Discussion

In this nationally representative sample of US women, GDM history was associated with a 4.26-percentage-point higher adjusted model-estimated 30-year CVD risk. Exploratory analyses detected the between-group difference in CKM stage 2 but not in stages 0–1. This pattern describes where the current risk-factor burden was expressed; it does not establish an independent stage effect. The change after adding current diabetes was likewise a structural sensitivity finding because current diabetes is itself a PREVENT input.

Observed-outcome studies provide important context. In Quebec, recurrent GDM or gestational hypertension was associated with progressively higher CVD hazards.^6^ In the Fremantle Diabetes Study Phase II, prior GDM was not associated with prevalent CVD or subsequent all-cause mortality among women with type 2 diabetes.^22^ In Tuscany, post-partum CVD hospitalizations were associated with pregestational or postgestational diabetes rather than GDM alone.^23^ Those studies evaluated clinical events in different populations; our national analysis addresses the complementary question of current absolute risk-factor burden. Diabetes duration and progression remain important determinants of later complications.^24,25^

Stage 2 was heterogeneous: current diabetes was present in 43.3% of women with GDM versus 13.7% without GDM, with 2.02 versus 1.64 defining components (Supplementary Table S10). Higher estimated risk was common in the current-diabetes phenotype, but this was not a GDM excess within that phenotype: descriptive mean risk was 32.5% with GDM and current diabetes versus 36.6% with current diabetes but no GDM. Current diabetes and associated risk factors should therefore be assessed directly rather than treating stage 2 as uniform or independent. This interpretation supports long-term follow-up after GDM.^26^

Current diabetes is a deterministic PREVENT input, so conditioning on it changes both the covariate distribution and the calculated outcome. The null-compatible GDM contrast is therefore partly expected from mathematical coupling. It cannot distinguish biological explanation from adjustment for an outcome component or show that GDM history is irrelevant. Descriptively, the unadjusted between-group difference was largely aligned with the current diabetes and risk-factor distribution captured by PREVENT.

For advanced CKM, the fully adjusted OR was 2.11 under both weighting schemes. The absolute difference was 5.27 points with MEC/availability weights and 11.37 points with fasting weights; the former interval crossed zero, and the estimates represent different target populations. Most GDM cases were classified through clinical CVD, only nine through the kidney component, and the risk-equation-only component was not elevated. These are case-composition findings, not mechanisms.

A 10-year risk of 20% corresponded numerically to a 30-year risk of about 54–58%, whereas a 30-year risk of 30% corresponded to a 10-year risk of about 6%. More women with GDM crossed only the descriptive 30-year anchor. This correspondence between model outputs is not outcome calibration, improved prediction, or a validated treatment threshold.

The findings support reproductive history in risk-factor assessment alongside current diabetes and CKM phenotype, not GDM-specific treatment thresholds or claims of improved outcomes.

GDM was self-reported, and pregnancy severity, treatment, and subsequent glycemic trajectory were unavailable. Although all comparison women had been pregnant and live-birth adjustment changed the estimate little, residual reproductive differences remain possible. Cross-sectional CKM stage and current diabetes preclude temporal or causal mediation analysis; the component analysis concerns prevalent disease. More frequent healthcare contact after GDM could increase detection of diagnosed risk factors, and healthcare access was not modeled. Stage 2 composition differed by GDM history, precluding a single-mechanism interpretation. Current-diabetes models were exploratory and structurally coupled to PREVENT; the small no-diabetes and diabetes strata (182 and 173 women with GDM) were imprecise.

The 30% anchor is descriptive and anchor-dependent. Subclinical-disease measurements were unavailable, and missing staging inputs were scored as criteria not met, so advanced CKM is a lower bound. PREVENT outputs are model estimates, not observed events; calibration in women with previous GDM was not tested. Approximately 28% lacked complete PREVENT inputs, and availability weighting cannot exclude residual selection bias. The statin proxy and body-mass-index truncation at 39.9 kg/m² (13.6% with GDM; 10.1% without) remain limitations. Smoking is also a PREVENT input, so the primary estimand is a total association under the observed risk-factor distribution, not an independent GDM effect. This nonpreregistered single-cohort study requires external replication with incident events and formal calibration.

## Conclusions

GDM history was associated with higher model-estimated 30-year CVD risk in this national sample, with the difference primarily expressed in CKM stage 2 in exploratory analyses. The findings quantify current risk-factor burden and support joint assessment of reproductive history, current diabetes, and CKM phenotype. They do not establish observed long-term events, independent GDM effects, incremental predictive utility, or a treatment threshold.

## Data Availability

The source data are publicly available from NHANES and the NCHS public-use linked mortality files. Derived analytic datasets are available from the corresponding author on reasonable request, subject to the NHANES data-use terms. A reproducibility addendum containing the analysis scripts, figure source data, the submission files, and a SHA-256 checksum manifest accompanies the submission.

https://wwwn.cdc.gov/Nchs/Nhanes/ContinuousNhanes/Default.aspx?BeginYear=2007

https://wwwn.cdc.gov/Nchs/Nhanes/ContinuousNhanes/Default.aspx?BeginYear=2009

https://wwwn.cdc.gov/Nchs/Nhanes/ContinuousNhanes/Default.aspx?BeginYear=2011

https://wwwn.cdc.gov/Nchs/Nhanes/ContinuousNhanes/Default.aspx?BeginYear=2013

https://wwwn.cdc.gov/Nchs/Nhanes/ContinuousNhanes/Default.aspx?BeginYear=2015

https://wwwn.cdc.gov/Nchs/Nhanes/ContinuousNhanes/Default.aspx?BeginYear=2017

https://www.cdc.gov/nchs/data-linkage/mortality-public.htm

## Acknowledgements

The authors thank the NHANES participants and staff.

## Declarations

## Code availability

The local analysis code includes raw-data import and cleaning, the analysis pipeline, figure scripts, and revision-time sensitivity analyses. The submitted addendum is a working archive for the revision analyses, not a public repository, and no immutable release or DOI is claimed.

## Funding

This research received no external funding.

## Competing interests

The authors declare no competing interests.

## Author contributions (CRediT)

Zixuan Guo: conceptualization, methodology, software, formal analysis, data curation, visualization, writing – original draft, project administration. Mengxu Dai: validation, investigation, writing – review and editing. Min Yang: validation, investigation, writing – review and editing. Jiyu Zhu: investigation, data curation, writing – review and editing. Limei Hao: conceptualization, supervision, writing – review and editing, project administration. Qiao Lu: validation, investigation, writing – review and editing. Zixuan Guo had full access to all data in the study and takes responsibility for the integrity of the data and the accuracy of the data analysis. All authors contributed to the manuscript and agree to be accountable for all aspects of the work.

## Reporting guideline

This study is reported in accordance with the Strengthening the Reporting of Observational Studies in Epidemiology (STROBE) statement for cross-sectional studies; the completed checklist is provided as a submission file.

## Declaration of Generative AI and AI-assisted technologies in the writing process

An AI-assisted tool was used for English-language editing of the manuscript. The authors specified and verified the analysis, reviewed every reported number against the saved outputs, and take full responsibility for the content. No AI tools were used for data generation, image creation, or analytic decision-making.

Supplementary Figure S1. Exploratory cardiovascular mortality. The tabled forest plot shows model-specific sample size, cardiovascular events, hazard ratio, 95% confidence interval, and exact p value before and after adding current diabetes and for GDM without current diabetes. There were 171 cardiovascular deaths in the eligible cohort, including 16 among women with GDM; the small number of GDM events precludes precise inference.

## Notes

### Competing Interest Statement

The authors have declared no competing interest.

### Author Declarations

The study used only openly available human data that were released to the public by the National Center for Health Statistics well before the analysis began, and no simulated data were used. All variables came from the continuous NHANES cycles 2007-2008 through 2017-2018, which are downloadable without application, registration, or a data-use agreement. Download pages: https://wwwn.cdc.gov/Nchs/Nhanes/ContinuousNhanes/Default.aspx?BeginYear=2007 https://wwwn.cdc.gov/Nchs/Nhanes/ContinuousNhanes/Default.aspx?BeginYear=2009 https://wwwn.cdc.gov/Nchs/Nhanes/ContinuousNhanes/Default.aspx?BeginYear=2011 https://wwwn.cdc.gov/Nchs/Nhanes/ContinuousNhanes/Default.aspx?BeginYear=2013 https://wwwn.cdc.gov/Nchs/Nhanes/ContinuousNhanes/Default.aspx?BeginYear=2015 https://wwwn.cdc.gov/Nchs/Nhanes/ContinuousNhanes/Default.aspx?BeginYear=2017

## References

1. Kramer CK, Campbell S, Retnakaran R. Gestational diabetes and the risk of cardiovascular disease in women: a systematic review and meta-analysis. Diabetologia. 2019;62:905–914. doi:10.1007/s00125-019-4840-2.

2. Tobias DK, Stuart JJ, Li S, et al. Association of History of Gestational Diabetes With Long-term Cardiovascular Disease Risk in a Large Prospective Cohort of US Women. JAMA Intern Med. 2017;177:1735–1742. doi:10.1001/jamainternmed.2017.2790.

3. Lee SM, Shivakumar M, Park JW, et al. Long-term cardiovascular outcomes of gestational diabetes mellitus: a prospective UK Biobank study. Cardiovasc Diabetol. 2022;21:221. doi:10.1186/s12933-022-01663-w.

4. Michalopoulou M, Piernas C, Jebb SA, Gao M, Astbury NM. Association of gestational diabetes with long-term risk of premature mortality, and cardiovascular outcomes and risk factors: A retrospective cohort analysis in the UK Biobank. Diabetes Obes Metab. 2024;26(7):2915–2924. doi:10.1111/dom.15612.

5. Xie W, Wang Y, Xiao S, Qiu L, Yu Y, Zhang Z. Association of gestational diabetes mellitus with overall and type specific cardiovascular and cerebrovascular diseases: systematic review and meta-analysis. BMJ. 2022;378:e070244. doi:10.1136/bmj-2022-070244.

6. Mussa J, Rahme E, Dahhou M, Nakhla M, Dasgupta K. Considering gestational diabetes and gestational hypertension history across two pregnancies in relationship to cardiovascular disease development: A retrospective cohort study. Diabetes Res Clin Pract. 2023;206:110998. doi:10.1016/j.diabres.2023.110998.

7. Casagrande SS, Linder B, Cowie CC. Prevalence of gestational diabetes and subsequent Type 2 diabetes among U.S. women. Diabetes Res Clin Pract. 2018;141:200–208. doi:10.1016/j.diabres.2018.05.010.

8. Dennison RA, Chen ES, Green ME, et al. The absolute and relative risk of type 2 diabetes after gestational diabetes: A systematic review and meta-analysis of 129 studies. Diabetes Res Clin Pract. 2021;171:108625. doi:10.1016/j.diabres.2020.108625.

9. Vounzoulaki E, Khunti K, Abner SC, Tan BK, Davies MJ, Gillies CL. Progression to type 2 diabetes in women with a known history of gestational diabetes: systematic review and meta-analysis. BMJ. 2020;369:m1361. doi:10.1136/bmj.m1361.

10. Ying Q, Xu Y, Zhang Z, Cai L, Zhao Y, Jin L. Gestational diabetes mellitus and risk of long-term all-cause and cardiac mortality: a prospective cohort study. Cardiovasc Diabetol. 2024;23:47. doi:10.1186/s12933-024-02131-3.

11. Retnakaran R, Shah BR. Role of type 2 diabetes in determining retinal, renal, and cardiovascular outcomes in women with previous gestational diabetes mellitus. Diabetes Care. 2017;40(1):101–108. doi:10.2337/dc16-1400.

12. Ndumele CE, Rangaswami J, Chow SL, et al. Cardiovascular-Kidney-Metabolic Health: A Presidential Advisory From the American Heart Association. Circulation. 2023;148:1606–1635. doi:10.1161/CIR.0000000000001184.

13. Ndumele CE, Rodriguez F, Dixon DL, et al. 2026 AHA/ACC/ADA/ASN Guideline for the Prevention, Detection, Evaluation, and Management of Cardiovascular-Kidney-Metabolic Syndrome. Circulation. 2026;154(4):e50–e158. doi:10.1161/CIR.0000000000001453.

14. Aggarwal R, Ostrominski JW, Vaduganathan M. Prevalence of Cardiovascular-Kidney-Metabolic Syndrome Stages in US Adults, 2011-2020. JAMA. 2024;331(21):1858–1860. doi:10.1001/jama.2024.6892.

15. Li J, Wei X. Association of cardiovascular-kidney-metabolic syndrome with all-cause and cardiovascular mortality: A prospective cohort study. Am J Prev Cardiol. 2025;22:100985. doi:10.1016/j.ajpc.2025.100985.

16. Boyer T, Peng AW, Fang M, et al. Reproductive risk factors and prevalence of cardiovascular-kidney-metabolic syndrome among young women. Am J Prev Cardiol. 2026;26:101432. doi:10.1016/j.ajpc.2026.101432.

17. Liu L, Lu JA, Velasquez EE, Ananth CV, Nguyen MH, Williams MA. Gestational diabetes and postpartum cardiovascular, kidney, and metabolic disorders. JAMA Netw Open. 2026;9(8):e2628578. doi:10.1001/jamanetworkopen.2026.28578.

18. Khan SS, Matsushita K, Sang Y, et al. Development and Validation of the American Heart Association’s PREVENT Equations. Circulation. 2024;149(6):430–449. doi:10.1161/CIRCULATIONAHA.123.067626.

19. National Center for Health Statistics. National Health and Nutrition Examination Survey: survey methods and analytic guidelines. https://www.cdc.gov/nchs/nhanes/.

20. National Center for Health Statistics. Public-use linked mortality files. https://www.cdc.gov/nchs/data-linkage/mortality-public.htm.

21. Inker LA, Eneanya ND, Coresh J, et al. New Creatinine-and Cystatin C-Based Equations to Estimate GFR without Race. N Engl J Med. 2021;385(19):1737–1749. doi:10.1056/NEJMoa2102953.

22. Gianatti E, Davis WA, Davis TME. Effect of prior gestational diabetes on the risk of cardiovascular disease and death in women with type 2 diabetes: The Fremantle Diabetes Study Phase II. J Diabetes Complications. 2024;38(8):108811. doi:10.1016/j.jdiacomp.2024.108811.

23. Seghieri G, Gualdani E, Campesi I, Franconi F, Francesconi P, Di Cianni G. Risk of cardiovascular events after gestational diabetes: a retrospective population study. Acta Diabetol. 2024;61(9):1143–1150. doi:10.1007/s00592-024-02297-y.

24. de Jong M, Woodward M, Peters SAE. Duration of diabetes and the risk of major cardiovascular events in women and men: A prospective cohort study of UK Biobank participants. Diabetes Res Clin Pract. 2022;188:109899. doi:10.1016/j.diabres.2022.109899.

25. He S, Wang J, Zhang X, et al. Long-term influence of type 2 diabetes and metabolic syndrome on all-cause and cardiovascular death, and microvascular and macrovascular complications in Chinese adults - A 30-year follow-up of the Da Qing Diabetes Study. Diabetes Res Clin Pract. 2022;191:110048. doi:10.1016/j.diabres.2022.110048.

26. Di Cianni G, Lacaria E, Lencioni C, Resi V. Preventing type 2 diabetes and cardiovascular disease in women with gestational diabetes – The evidence and potential strategies. Diabetes Res Clin Pract. 2018;145:184–192. doi:10.1016/j.diabres.2018.04.021.

