## Supplementary Material for "Thirty-year cardiovascular risk after gestational diabetes across cardiovascular-kidney-metabolic stages: a cross-sectional NHANES analysis"

**Contents.** This supplement provides the cohort flow, availability-weighting diagnostics, complete model outputs, the exploratory stage 2 current-diabetes models, the two-threshold cross-classification, the component decomposition, sensitivity analyses, the stage 2 composition, and the exploratory mortality analysis. The main text cites Table S4 for the age- and race-adjusted and PREVENT full-specification estimates and Table S7 for the threshold cross-classification.

#### Supplementary Methods 1. Availability weighting

PREVENT availability models were fit separately in the full eligible cohort and in women aged 30–59 years. The numerator contained GDM category, age, race and ethnicity, and survey cycle. The denominator additionally contained education, income-to-poverty ratio, body mass index, current diabetes, hypertension, and clinical cardiovascular disease. Models used MEC-weighted binomial regression. Stabilized weights were calculated as the predicted availability probability from the numerator model divided by that from the denominator model. Among participants with available PREVENT inputs, weights were trimmed at the 1st and 99th percentiles and multiplied by WTMEC2YR/6. For diagnostic inference, the fully covariate-adjusted availability model was also fit using complex-survey binomial regression with MEC weights, strata, and primary sampling units. This refit changed only the reported interval and P value, not the predicted probabilities or inverse-probability weights.

| Item | Full cohort | Age 30–59 years |
| --- | --- | --- |
| Eligible before availability weighting | 10,444 | 6,491 |
| PREVENT base input available | 7,511 | 4,574 |
| Availability, % | 71.9 | 70.5 |
| Trimmed stabilized-weight range | 0.83–1.23 | 0.80–1.23 |
| Effective sample size after MEC × availability weighting | 3,860 | 2,462 |
| Positive fasting-weight sample with PREVENT input | 3,431 | 2,065 |

In the covariate-adjusted complex-survey availability model, the odds ratio for PREVENT input availability associated with GDM history was 0.92 (95% CI 0.69–1.24; $p=0.580$; $N=10,444$) in the full cohort and 0.85 (0.62–1.18; $p=0.335$; $N=6,491$) among women aged 30–59 years.

Balance was assessed with standardized differences between the full eligible cohort and the PREVENT-available sample, before and after availability weighting, for every term in the availability models, including the missing-indicator term. Three survey-cycle terms exceeded an absolute standardized difference of 0.10, and the largest was 0.227 before and 0.226 after weighting. Weighting therefore changed the distribution of most covariates only marginally. These diagnostics describe observed selection and balance only; unmeasured or residual selection bias remains possible, and the cycle imbalance is addressed separately by leave-one-cycle-out analyses rather than by the weights.

### Supplementary Methods 2. Analysis status and inference boundaries

The overall 30-year comparison is primary. Stage-specific comparisons, the 30% threshold cross-classification, component analyses, and models adding current diabetes were exploratory and are reported as hypothesis-generating. The analysis was not preregistered. Primary P values are unadjusted, and no multiplicity adjustment is claimed.

For advanced CKM, MEC weights with stabilized availability weights were primary because stages 3–4 are defined by clinical CVD, very-high-risk CKD, or 10-year PREVENT risk. Fasting-weighted estimates using WTSAF2YR/6 were sensitivity analyses with a different target population, reflecting the fasting-dependent components used in earlier CKM stages. The primary PREVENT base-risk analysis also used WTMEC2YR/6 with stabilized availability weights; fasting-weighted PREVENT estimates were sensitivity analyses. Current diabetes is itself a PREVENT input; current-diabetes adjustment and stratification therefore describe the structure and precision of model-estimated between-group differences and do not identify causal mediation, independence, or absence of a residual association. Mortality was exploratory. No observed 30-year cardiovascular events were available. Regression Ns and Cox event counts were extracted from fitted model objects after all remaining missingness was applied.

The stage 2 current-diabetes model used the same covariate set as the main stage-specific model (age, race and ethnicity, education, income-to-poverty ratio, and smoking) plus current diabetes. It was fitted in the same 2,231 women. The two stage 2 current-diabetes strata used the same covariate set without current diabetes and were fitted separately among women with and without current diabetes. These models are descriptive and were not powered for interaction.

### Table S1. Cohort flow

| Step | N |
| --- | --- |
| All NHANES participants, 2007–2018 | 59,842 |
| Women aged 30–79 years | 13,724 |
| Pregnancy history and GDM response available | 10,681 |
| Not pregnant at examination and pregnancy status known or not applicable | 10,475 |
| Mortality linkage eligible | 10,445 |
| Positive MEC examination weight | 10,445 |
| At least one core CKM measurement | 10,444 |

The 206 pregnancy-status exclusions comprise 126 currently pregnant women and 80 with unknown status; the 30 mortality-linkage exclusions and the one core-measurement exclusion occur after this step. Restoring the 30 linkage-ineligible participants gave an expanded source cohort of 10,474 and added 8 participants to the 30-year risk analysis set. The overall and stage-specific estimates were essentially unchanged (Table S9).

### Table S2. Age-band advanced CKM prevalence using MEC + availability IPW

| Age band | No GDM, n | Prevalence, % (95% CI) | GDM, n | Prevalence, % (95% CI) |
| --- | --- | --- | --- | --- |
| 30–39 | 1,113 | 2.54 (1.37–3.71) | 167 | 3.07 (0.23–5.91) |
| 40–49 | 1,396 | 4.43 (3.31–5.55) | 207 | 2.81 (0.74–4.88) |
| 50–59 | 1,471 | 7.61 (5.88–9.33) | 167 | 15.98 (8.31–23.64) |
| 60–69 | 1,766 | 14.41 (12.21–16.60) | 94 | 33.96 (15.58–52.35) |
| 70–79 | 1,045 | 45.73 (41.96–49.51) | 19 | 42.28 (13.45–71.12) |

The oldest GDM cell contains only 19 participants and should not be used to infer saturation or reversal. The joint GDM-by-age-band Wald test in the broader model gave $p=0.090$.

### Table S3. Complete advanced-CKM model output

| Model | Input N | Model N | OR (95% CI) | p |
| --- | --- | --- | --- | --- |
| Unadjusted, MEC | 7,511 | 7,445 | 0.87 (0.61–1.23) | 0.421 |
| Age + race, MEC | 7,511 | 7,445 | 1.92 (1.26–2.92) | 0.0027 |
| Fully covariate-adjusted, MEC | 7,511 | 6,770 | 2.11 (1.35–3.32) | 0.0015 |
| Unadjusted, availability IPW | 7,511 | 7,445 | 0.87 (0.61–1.24) | 0.430 |
| Age + race, availability IPW | 7,511 | 7,445 | 1.92 (1.26–2.93) | 0.0029 |
| Fully covariate-adjusted, availability IPW | 7,511 | 6,770 | 2.11 (1.34–3.32) | 0.0016 |
| Fully covariate-adjusted, fasting weight | 3,431 | 3,077 | 2.11 (1.11–4.02) | 0.024 |
| PREVENT full risk specification, MEC | 7,511 | 6,770 | 2.27 (1.44–3.58) | $<0.001$ |
| Age 30–69 years, availability IPW | 6,442 | 5,812 | 2.19 (1.40–3.43) | $<0.001$ |
| No current diabetes, availability IPW | 5,958 | 5,378 | 1.20 (0.55–2.63) | 0.639 |
| Current diabetes, availability IPW | 1,553 | 1,392 | 1.76 (0.96–3.20) | 0.065 |

Input N is the number eligible before fitting; model N is extracted from the fitted model after all covariate-specific missingness. Full covariate adjustment: age, race and ethnicity, education, income-to-poverty ratio, and smoking. The component analysis required complete component information, leaving 7,445 of 7,511 women in the MEC + availability-IPW set.

### Table S4. Complete 30-year PREVENT difference output

| Analysis | Input N | Model N | Adjusted difference, pp (95% CI) | p |
| --- | --- | --- | --- | --- |
| Complete case, MEC weight | 4,574 | 4,155 | 4.36 (2.95–5.76) | <0.001 |
| Primary IPW, age + race | 4,574 | 4,521 | 4.22 (2.74–5.70) | <0.001 |
| Primary IPW, full covariate adjustment | 4,574 | 4,155 | 4.26 (2.90–5.62) | <0.001 |
| PREVENT full risk specification | 4,574 | 4,155 | 4.08 (2.77–5.38) | <0.001 |
| CKM stages 0–1 | 1,976 | 1,648 | 0.07 (−0.37 to 0.50) | 0.762 |
| CKM stage 2 | 2,446 | 2,231 | 4.61 (2.91–6.31) | <0.001 |
| CKM stages 0–2 | 4,269 | 3,879 | 3.80 (2.41–5.18) | <0.001 |
| No current diabetes | 3,937 | 3,567 | −0.12 (−0.67 to 0.44) | 0.680 |
| Current diabetes | 637 | 588 | −0.11 (−2.55 to 2.34) | 0.932 |
| Fasting weight, all age 30–59 | 2,065 | 1,870 | 4.92 (2.88–6.97) | <0.001 |
| Fasting weight, CKM stages 0–2 | 1,916 | 1,738 | 4.58 (2.49–6.66) | <0.001 |
| All women, additionally adjusted for current diabetes | 4,574 | 4,155 | −0.23 (−1.03 to 0.57) | 0.571 |
| CKM stage 2, additionally adjusted for current diabetes | 2,446 | 2,231 | −0.24 (−1.35 to 0.87) | 0.676 |
| No-statin extreme scenario | 4,574 | 4,155 | 4.40 (3.02–5.78) | <0.001 |
| All-statin extreme scenario | 4,574 | 4,155 | 4.30 (2.89–5.71) | <0.001 |

Input N is the number eligible before fitting; model N is extracted after covariate-specific missingness. Current diabetes is itself a PREVENT input, so the corresponding analyses are structural descriptions rather than mediation or independence tests.

### Table S5. GDM-by-current-diabetes group means

| Group | N | Mean 10-year risk, % (95% CI) | Mean 30-year risk, % (95% CI) |
| --- | --- | --- | --- |
| No GDM, no current diabetes | 3,552 | 2.12 (2.04–2.20) | 12.61 (12.24–12.98) |
| GDM history, no current diabetes | 336 | 1.58 (1.39–1.78) | 10.33 (9.33–11.32) |
| No GDM, current diabetes | 428 | 9.78 (8.96–10.60) | 36.60 (34.93–38.26) |
| GDM history, current diabetes | 205 | 7.90 (6.80–9.00) | 32.51 (30.17–34.84) |

These are descriptive MEC + availability-IPW means, not independent-effect estimates. Current diabetes is itself a PREVENT input.

### Table S6. Stage 2 current-diabetes models and strata

| Analysis | Model N | No GDM, % (SE) | GDM, % (SE) | Difference, pp (95% CI) | p |
| --- | --- | --- | --- | --- | --- |
| CKM stage 2, main model | 2,231 | 18.7 (0.2) | 23.3 (0.8) | 4.61 (2.91–6.31) | <0.001 |
| CKM stage 2, additionally adjusted for current diabetes | 2,231 | 19.3 (0.2) | 19.1 (0.5) | −0.24 (−1.35 to 0.87) | 0.676 |

| Analysis | Model N | No GDM, % (SE) | GDM, % (SE) | Difference, pp (95% CI) | p |
| --- | --- | --- | --- | --- | --- |
| CKM stage 2, no current diabetes | 1,741 | 16.2 (0.2) | 15.7 (0.4) | −0.51 (−1.30 to 0.28) | 0.204 |
| CKM stage 2, current diabetes | 490 | 33.3 (0.8) | 33.8 (1.1) | 0.54 (−1.97 to 3.05) | 0.674 |

All models adjusted for age, race and ethnicity, education, income-to-poverty ratio, and smoking. The current-diabetes model adds current diabetes to that set. The stratum-specific models use the same set without current diabetes. These analyses are exploratory and descriptive; current diabetes is a PREVENT input, so the attenuation is structural and cannot be interpreted as mediation.

### Table S7. Two-threshold cross-classification and numerical correspondence

Women aged 30–59 years with both estimates and a GDM response (n=4,521). Percentages are survey-weighted with SE in parentheses; counts are unweighted. The 10-year threshold is 20%, the CKM stage 3 criterion. The 30-year anchor is 30%, a descriptive threshold.

#### Panel A. Classification of the two thresholds.

| Group | n | Both below | Long horizon only | Both at or above |
| --- | --- | --- | --- | --- |
| No GDM, all women aged 30–59 | 3,980 | 90.60 (0.62) | 8.86 (0.58) | 0.54 (0.14) |
| GDM, all women aged 30–59 | 541 | 80.58 (2.74) | 18.40 (2.61) | 1.03 (0.36) |
| No GDM, CKM stages 0–2 | 3,724 | 92.06 (0.56) | 7.94 (0.56) | 0.00 (0.00) |
| GDM, CKM stages 0–2 | 498 | 84.34 (2.53) | 15.66 (2.53) | 0.00 (0.00) |

#### Panel B. Numerical correspondence of the two model outputs (survey-weighted, descriptive).

| Quantity | Value (IQR where shown) | 95% CI or note |
| --- | --- | --- |
| Spearman correlation of 10- and 30-year estimates | 0.997 | descriptive |
| Overlap of the top weighted decile | 92.8% | descriptive |
| Agreement coefficient $\kappa$, top weighted decile | 0.916 | computed from weighted proportions, not a design-weighted kappa |
| Median 30-year/10-year ratio | 6.95 | median of individual ratios; dominated by low-risk women, not a constant conversion factor |
| 30-year risk among women with 10-year risk 18–22% (n=24) | 54.2% (IQR 52.7–58.5) | 49.0–59.6 |
| 10-year risk among women with 30-year risk 29–31% (n=90) | 6.0% (IQR 5.7–6.5) | 5.9–6.5 |

Panel B summarizes correspondence between two deterministic model outputs. It is not calibration against observed events and provides no evidence of predictive improvement.

#### Panel C. Main between-group difference models for the long-horizon-only proportion.

| Analysis | Model n | Difference, pp (95% CI) | P |
| --- | --- | --- | --- |

| Analysis | Model n | Difference, pp (95% CI) | P |
|---|---|---|---|
| All women, unadjusted | 4,521 | 9.54 (4.45–14.64) | 0.0002 |
| All women, fully adjusted | 4,155 | 11.37 (6.23–16.52) | <0.0001 |
| CKM stages 0–2, unadjusted | 4,222 | 7.72 (2.75–12.69) | 0.0023 |
| CKM stages 0–2, fully adjusted | 3,879 | 9.63 (4.61–14.66) | 0.0002 |

The direction was positive at every anchor tested (20%, 25%, 30%, 35%, and 40%), so the sign does not depend on the 30% choice. The magnitude did depend on the anchor, and the 30% anchor produced the largest adjusted estimate. The 30% anchor is therefore illustrative rather than uniquely determined.

### Table S8. Component decomposition of advanced CKM

Components are mutually exclusive and applied in framework order. Prevalence is survey-weighted in the MEC + availability-IPW analysis set (n=7,445). Age- and race-adjusted odds ratios use that set; fully adjusted models use n=6,770 because of covariate missingness. The risk-equation component requires neither clinical cardiovascular disease nor very-high-risk kidney disease.

| Component | No GDM, % (SE) | GDM, % (SE) | Age- and race-adjusted OR (95% CI) | Fully adjusted OR (95% CI) | P (fully adjusted) | GDM cases, n | No-GDM cases, n |
|---|---|---|---|---|---|---|---|
| Clinical cardiovascular disease | 8.45 (0.49) | 9.40 (1.64) | 1.85 (1.20–2.85) | 2.01 (1.27–3.17) | 0.0029 | 64 | 702 |
| Very-high-risk CKD without clinical CVD | 0.60 (0.09) | 0.96 (0.37) | 2.72 (1.12–6.63) | 2.09 (0.81–5.39) | 0.126 | 9 | 71 |
| PREVENT 10-year risk ≥20% only | 3.81 (0.28) | 1.01 (0.35) | 1.06 (0.47–2.38) | 1.37 (0.65–2.91) | 0.413 | 12 | 356 |
| Not advanced | 87.14 (0.54) | 88.64 (1.71) | — | — | — | 569 | 5,662 |

Full adjustment included age, race and ethnicity, education, income-to-poverty ratio, and smoking. The clinical cardiovascular disease association was robust; the kidney component attenuated and lost precision; the risk-equation component was not elevated. The kidney component contained nine exposed cases; Firth-penalized estimates were 2.39 (1.19–4.80) age- and race-adjusted and 1.84 (0.86–3.92) fully adjusted, and the replicate-weight interval was 0.26–29.0.

### Table S9. Sensitivity analyses

#### Panel A. Advanced CKM odds ratio.

| Analysis | Weight | Model N | OR (95% CI) | p |
|---|---|---|---|---|

| Analysis | Weight | Model N | OR (95% CI) | p |
| --- | --- | --- | --- | --- |
| Main analysis | MEC + availability IPW | 6,770 | 2.11 (1.34–3.32) | 0.0016 |
| Main analysis | Fasting | 3,077 | 2.11 (1.11–4.02) | 0.024 |
| Complete CKM determinants | MEC + availability IPW | 6,680 | 2.04 (1.29–3.24) | 0.0027 |
| Complete CKM determinants | Fasting | 3,035 | 2.00 (1.03–3.90) | 0.040 |
| Missing-indicator covariates | MEC + availability IPW | 7,445 | 2.16 (1.40–3.33) | <0.001 |
| Missing-indicator covariates | Fasting | 3,401 | 2.16 (1.21–3.88) | 0.010 |
| Body mass index 18.5–39.9 $kg/m^2$ | MEC + availability IPW | 5,971 | 1.84 (1.12–3.03) | 0.017 |
| Body mass index 18.5–39.9 $kg/m^2$ | Fasting | 2,704 | 2.41 (1.13–5.13) | 0.024 |
| Borderline GDM counted as GDM | MEC + availability IPW | 6,832 | 2.00 (1.31–3.05) | 0.002 |
| Borderline GDM counted as GDM | Fasting | 3,106 | 2.07 (1.16–3.69) | 0.015 |

### Panel B. Adjusted 30-year PREVENT difference.

| Analysis | Weight | Model N | Difference, pp (95% CI) | p |
| --- | --- | --- | --- | --- |
| Main analysis, all women aged 30–59 | MEC + availability IPW | 4,155 | 4.26 (2.90–5.62) | <0.001 |
| Including linkage-ineligible participants, all women | MEC + availability IPW | 4,160 | 4.26 (2.91–5.62) | <0.001 |
| Including linkage-ineligible participants, stages 0–1 | MEC + availability IPW | 1,651 | 0.09 (−0.34 to 0.52) | 0.688 |
| Including linkage-ineligible participants, stage 2 | MEC + availability IPW | 2,233 | 4.61 (2.91–6.31) | <0.001 |
| Excluding clinical CVD, all women | MEC + availability IPW | 3,912 | 3.92 (2.53–5.30) | <0.001 |
| Excluding clinical CVD, all women | Fasting | 1,749 | 4.76 (2.64–6.87) | <0.001 |
| Main analysis, CKM stages 0–2 | MEC + availability IPW | 3,879 | 3.80 (2.41–5.18) | <0.001 |
| Complete early-CKM determinants, stages 0–2 | MEC + availability IPW | 1,765 | 4.53 (2.46–6.61) | <0.001 |
| Missing-indicator covariates, all women | MEC + availability IPW | 4,521 | 4.47 (3.09–5.86) | <0.001 |
| Missing-indicator covariates, stages 0–2 | MEC + availability IPW | 4,222 | 3.93 (2.56–5.30) | <0.001 |
| Body mass index 18.5–39.9 $kg/m^2$, all women | MEC + availability IPW | 3,612 | 3.82 (2.43–5.21) | <0.001 |
| Body mass index 18.5–39.9 $kg/m^2$, stages 0–2 | MEC + availability IPW | 3,405 | 3.50 (2.09–4.91) | <0.001 |

| Analysis | Weight | Model N | Difference, pp (95% CI) | p |
| --- | --- | --- | --- | --- |
| Borderline GDM counted as GDM | MEC + availability IPW | 4,204 | 3.65 (2.35–4.96) | <0.001 |

The complete-determinant restriction addresses the possibility that missing staging criteria were scored as absent. It reduced the advanced-CKM odds ratio from 2.11 to 2.04 and left the confidence interval above 1 in both weighting schemes, although the fasting interval lower limit (1.03) is close to 1. Missing-indicator models gave estimates close to the main models. Restricting body mass index to the range accepted by PREVENT reduced the 30-year difference by about 0.4 points and the advanced-CKM odds ratio in the availability-weighted sample; the direction was unchanged. Excluding women with clinical cardiovascular disease reduced the 30-year difference from 4.26 to 3.92 points in the availability-weighted sample. The linkage-eligibility sensitivity analysis rebuilt PREVENT inputs and availability weights after restoring all 30 excluded participants; 8 entered the expanded 30-year risk set (n=4,529). All rows are revision-time analyses and do not replace the main models.

### Table S10. Composition of CKM stage 2 by GDM history

Among women classified as CKM stage 2 with PREVENT inputs (n=2,446 before covariate-specific exclusion; the fitted stage 2 model used n=2,231), the four defining components were not mutually exclusive. Percentages are survey-weighted and use the MEC + availability-IPW design; n is unweighted.

| Component | No GDM (n=2,091) | GDM (n=355) |
| --- | --- | --- |
| Current diabetes, % (SE) | 13.65 (1.00) | 43.31 (4.42) |
| Hypertension, % (SE) | 69.99 (1.56) | 60.65 (3.38) |
| Lipid/metabolic-syndrome criterion, % (SE) | 64.46 (1.80) | 77.73 (2.66) |
| Moderate-to-high-risk CKD, % (SE) | 16.07 (1.22) | 19.87 (3.22) |
| Defining components, mean (SE) | 1.64 (0.02) | 2.02 (0.08) |
| One component, % | 50.45 | 37.23 |
| Two components, % | 37.15 | 30.61 |
| Three components, % | 10.19 | 25.53 |
| Four components, % | 2.21 | 6.63 |

The table is descriptive. It shows that stage 2 is a composite in both groups, that current diabetes is much more common after GDM (43.3% vs 13.7%), and that multimorbidity is more common after GDM (three or four components, 32.2% vs 12.4%). It does not identify a single component as the mechanism of the 30-year difference.

### Table S11. Exploratory cardiovascular mortality

| Analysis | Model N | CVD deaths in model | HR (95% CI) | p |
| --- | --- | --- | --- | --- |
| GDM history, age + race | 10,345 | 169 | 2.13 (1.08–4.20) | 0.029 |
| GDM history + current diabetes | 10,342 | 169 | 1.38 (0.67–2.81) | 0.382 |
| GDM alone vs no diabetes/no GDM | 10,356 | 169 | 1.85 (0.59–5.76) | 0.289 |
| High component burden within CKM 0–2 | 6,231 | 39 | 1.73 (0.64–4.69) | 0.278 |
| High burden, fasting subsample | 2,836 | 17 | 2.18 (0.53–9.05) | 0.282 |
| Per 5 pp higher 30-year PREVENT within CKM 0–2 | 4,222 | 13 | 1.34 (0.99–1.81) | 0.061 |

The eligible cohort contained 171 cardiovascular deaths; the GDM group contributed 16. Model-specific Ns and event counts reflect additional covariate missingness. These analyses are exploratory and do not establish independent, mediated, or causal effects.

### Figure S1. Exploratory cardiovascular mortality

The figure shows model-specific sample sizes, cardiovascular events included in each fitted model, hazard ratios, 95% confidence intervals, and exact p values before and after adding current diabetes, and for GDM without current diabetes. The source file is output/v11_4_figures/FigureS1_exploratory_mortality.png; the vector PDF is in the same directory. The estimates are exploratory and do not establish independent, mediated, or causal effects.

### Reproducibility

The reproducibility addendum contains the analysis scripts, figure source data, submission files, and SHA-256 checksums. It does not contain participant-level derived datasets; those remain in the authors' local project directory. Scripts for the stage 2 current-diabetes analysis, the mortality-linkage eligibility sensitivity analysis, and Figures 1 and 2 are included, together with their output tables.
